# Calibration Drift of Baseline-Trained OCT Biomarker Classifiers at Follow-Up in Diabetic Macular Disease: a Paired Analysis of the OLIVES Dataset

**DOI:** 10.64898/2026.12.04.26369726

**Authors:** Parvez Ali, Sajad Ali

## Abstract

Optical coherence tomography (OCT) biomarker classifiers are usually validated at a single visit, although treatment monitoring requires repeated scans. We asked whether probabilities from classifiers trained and calibrated on baseline scans remain accurate at follow-up in the same eyes. Using the public OLIVES dataset (96 eyes of 87 patients; 9,408 B-scans from the first and last labeled visits), we trained ResNet-18 classifiers for five biomarkers on baseline scans and tested them on held-out patients at both visits. For intraretinal fluid (IRF), whose prevalence fell from 58.0% to 28.9%, the model still ranked scans well (area under the receiver operating characteristic curve, 0.952 vs 0.923), but its probabilities became too high: expected calibration error rose from 0.037 to 0.083 (difference, 0.047; 95% confidence interval, 0.016 to 0.075). At a 0.5 threshold, it missed nearly one in five IRF-positive B-scans at follow-up, compared with one in twelve at baseline. The fall in prevalence accounted for the overprediction, but IRF-positive scans also scored lower after treatment, so prevalence-only corrections did not restore calibration; post hoc recalibration with labeled follow-up scans from other patients did. The IRF finding held across five trained models but came mainly from TREX-DME; other biomarkers changed less consistently. Classifiers intended for treatment monitoring should be evaluated, and recalibrated if needed, at the follow-up stage where they will be used.

## 1 Introduction

Diabetic macular edema (DME) is monitored repeatedly over months or years. Optical coherence tomography (OCT) is central to this monitoring: it is used to detect retinal fluid, judge the response to anti-vascular endothelial growth factor therapy, and decide when to retreat [1, 2, 3]. Deep-learning models detect and quantify OCT biomarkers accurately [4, 5] and could support monitoring across visits, but most have been developed and evaluated on scans from a single time point [6, 7].

This matters because scans change during treatment. Fluid becomes less common, lesions shrink, and their appearance changes. A model trained on baseline scans may therefore meet a different data distribution at follow-up, even when the patients, device, and clinical setting stay the same [8]. Because treatment changes how a biomarker looks as well as how often it is present, for example when residual fluid is smaller or less conspicuous, a change in prevalence may not fully describe the shift.

Such a shift can distort predicted probabilities even when the ranking of scans is preserved. The area under the receiver operating characteristic curve (AUROC) measures how well a model separates positive from negative scans, not whether its probabilities are accurate [9]. For a well-calibrated model, a predicted probability of 0.8 means that the biomarker is present in about 80% of comparable scans. Calibration matters whenever outputs are compared across visits, turned into decision thresholds, or used to prioritize scans for review [9, 10], and it can deteriorate over time while discrimination stays relatively stable [11, 12]. Longitudinal deep-learning studies in ophthalmology have mostly used serial imaging to detect or predict progression or future disease activity [13, 14, 15]. Less attention has been paid to whether probabilities from a classifier developed at one visit remain valid in the same eyes after treatment. The OLIVES dataset provides B-scan-level biomarker labels from the first and last labeled visits of eyes in two clinical trials, and its original analysis showed that classification performance does not transfer perfectly between visits [16].

We used OLIVES to test whether OCT biomarker classifiers trained and calibrated on baseline scans give reliable probabilities at follow-up in the same treated eyes. We expected calibration to worsen for treatment-responsive biomarkers, whose prevalence was expected to fall, but not for comparison biomarkers with stable prevalence. We compared calibration and discrimination between visits, examined the consequences at a fixed decision threshold, and asked whether the change in prevalence explains, or can correct, any loss of calibration. In a post hoc analysis, we also explored whether labeled follow-up data can recalibrate the probabilities without retraining the model.

## 2 Methods

We performed a retrospective secondary analysis of version 2 of the public OLIVES dataset [16]. OLIVES contains Heidelberg Spectralis OCT volumes from two prospective studies at Retina Consultants of Texas. The PRIME trial (NCT03531294) enrolled eyes with diabetic retinopathy without center-involving DME that were treated with aflibercept. The TREX-DME trial (NCT01934556) enrolled eyes with center-involving DME treated with ranibizumab on a monthly or treat-and-extend schedule, with or without navigated laser [16, 17].

We included all 96 study eyes (40 PRIME, 56 TREX-DME) of 87 patients with biomarker labels at both the first and the last labeled visit; nine patients contributed both eyes. Each volume contains 49 horizontal B-scans, giving 9,408 labeled B-scans (4,704 per visit). Fellow eyes without biomarker labels, fundus photographs, and unlabeled intermediate visits were not used. Before model development, we checked the downloaded files against the published label archive and removed duplicate or incomplete unlabeled volumes; no labeled volume was excluded.

In OLIVES, a trained grader masked to clinical information labeled each B-scan for the presence or absence of each biomarker, and a retinal specialist adjudicated difficult cases [16]. These labels served as the reference standard. Before model training, we chose three biomarkers expected to change with treatment: intraretinal fluid (IRF), diffuse retinal thickening or macular edema (DRT/ME), and intraretinal hyperreflective foci (IRHRF). Fully attached vitreous face (FAVF) and partially attached vitreous face (PAVF) served as comparison biomarkers because their prevalence was not expected to change much. Nine follow-up B-scans with missing labels (three for FAVF and six for PAVF) were excluded from the analysis of that biomarker only. The study is reported following the TRIPOD+AI and CLAIM guidelines where applicable [18, 19]; ethics approval is described under Declarations.

### 2.1 Model development

Patients were split into five folds balanced by trial, and both eyes and both visits of a patient were always kept in the same fold (Figure 1). In each cross-validation round, one fold of 17–18 patients was held out for testing; of the remaining patients, 10 formed the validation set and 59–60 the training set. Training and validation used baseline scans only, so the models never saw a follow-up scan during development. Splitting by patient prevents the leakage that inflates performance when B-scans from the same eye appear in both training and test sets [20].

**Figure 1:**
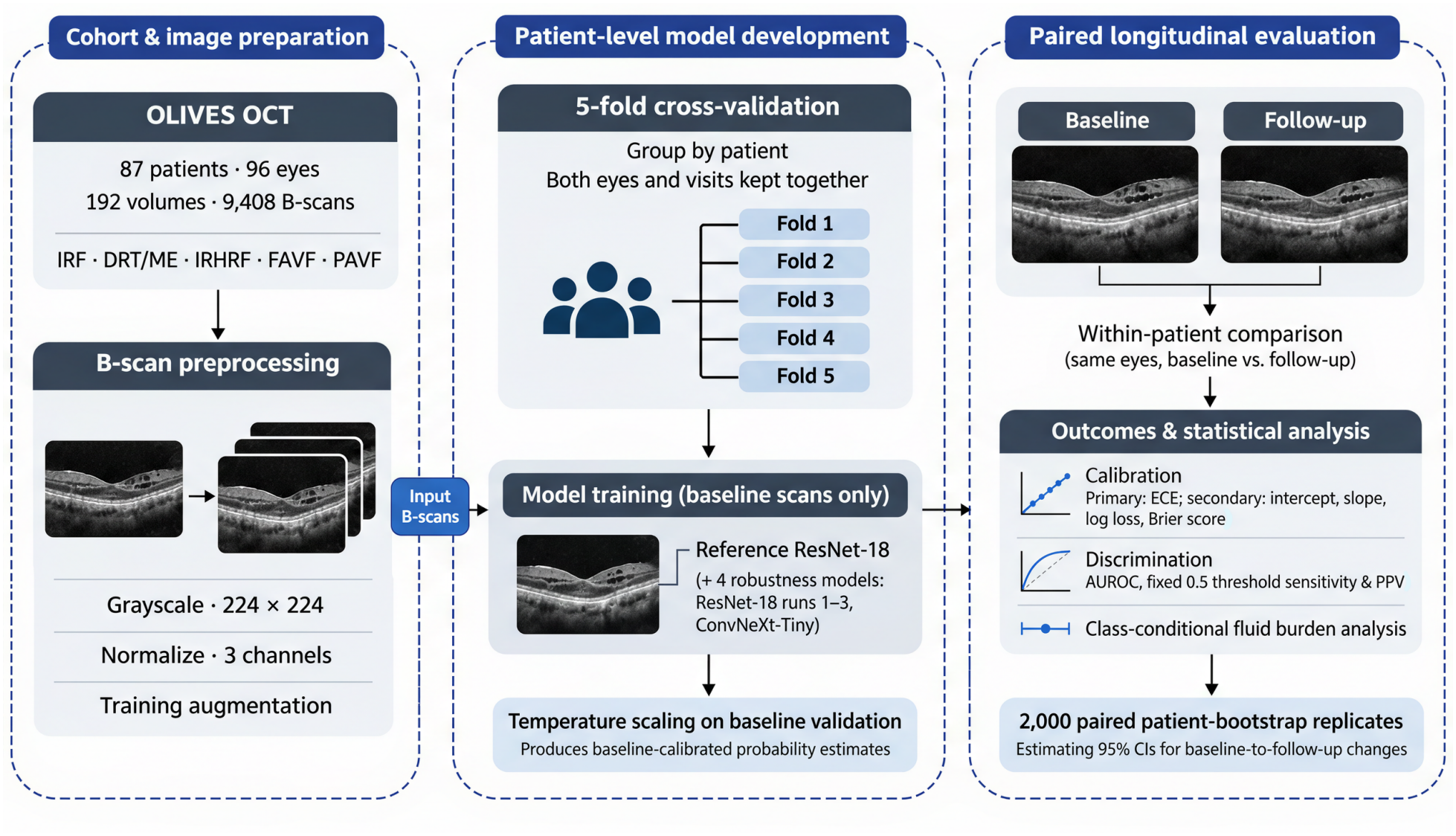
Study design and longitudinal evaluation workflow. B-scans from 96 eyes (87 patients) were split into five patient-grouped folds, keeping both eyes and both visits of each patient together. In each round, models were trained on baseline B-scans of 59–60 patients, with early stopping and temperature scaling on baseline B-scans of 10 validation patients. The fixed model then scored baseline and follow-up B-scans of the 17–18 held-out patients, and calibration, discrimination, and threshold metrics were compared in the same eyes (95% CIs from 2,000 paired patient-bootstrap resamples).

The reference model was a ResNet-18 [21] initialized with ImageNet weights (checked against the published checksum), with five sigmoid outputs, one per biomarker. B-scans were resized to 224×224 pixels and normalized, and training images were augmented with horizontal flips, small translations, and brightness changes. Models were trained with binary cross-entropy loss and the AdamW optimizer (learning rate 3×10^−4^, weight decay 10^−4^, batch size 64, cosine schedule) for up to 12 epochs, with early stopping on the mean validation AUROC (patience, three epochs). After training, one temperature per biomarker was fitted on the baseline validation set by minimizing log loss [22]. The models and temperatures were then fixed and applied unchanged to baseline and follow-up B-scans of the held-out patients. Pooling the five test folds gave one out-of-fold prediction for every B-scan at each visit.

### 2.2 Outcomes and statistical analysis

The primary outcome, defined before model training, was the change in expected calibration error (ECE) from baseline to follow-up. ECE is the average absolute difference between predicted probabilities and observed biomarker frequencies; lower values mean better calibration. We computed it with 15 bins of approximately equal size and, because ECE depends on the binning [23, 24], repeated the analysis with 10 and 20 bins.

Secondary outcomes were AUROC for discrimination, the Brier score for overall probability accuracy, and the mean prediction error (mean predicted probability minus observed prevalence). We also estimated the logistic calibration intercept, with the slope fixed at 1, and the calibration slope [9]; a negative intercept indicates systematic overprediction, and a slope below 1 indicates probabilities that are too extreme. To show the practical consequences, we calculated sensitivity, specificity, positive predictive value (PPV), and negative predictive value (NPV) at a fixed threshold of 0.5, and the mean predicted probability separately for reference-positive and reference-negative B-scans. To express IRF calibration at the volume level, we summed the B-scan probabilities in each volume, which gives the model’s expected number of IRF-positive B-scans, and compared this with the observed number.

The patient was the unit of resampling. We estimated 95% percentile confidence intervals (CIs) from 2,000 paired patient-level bootstrap resamples. Each resampled patient contributed both eyes, where available, and both visits, so baseline values, follow-up values, and their difference were always estimated in the same patients. The intervals are conditional on the fitted models and do not reflect variation from retraining. We did not adjust for multiple comparisons, so secondary findings are exploratory.

To check that the findings did not depend on one training run, we repeated the analysis with four additional models trained on the same splits with the same general protocol: three ResNet-18 models with different random seeds and one ConvNeXt-Tiny model [25]. These models came from an earlier version of the pipeline in which the ImageNet initialization was not recorded and image translations could wrap around the image border. We also analyzed each trial separately and repeated the evaluation after excluding 11 eyes whose last labeled visit came early in follow-up.

### 2.3 Prevalence-shift analyses

If only prevalence changes (pure label shift), positive and negative scans look the same at both visits; overprediction then follows predictably and can, in principle, be corrected with unlabeled follow-up scans [26, 27, 28]. We examined this in two ways. First, we split the change in mean prediction error into a component due to the change in prevalence and a class-conditional component due to changes in the scores of reference-positive and reference-negative B-scans. Under pure label shift, the class-conditional component should be close to zero. Second, we applied two established label-shift corrections, maximum-likelihood label-shift estimation (MLLS) [26, 28] and black-box shift estimation (BBSE) [27]. Both estimate the follow-up prevalence from unlabeled follow-up predictions, after which ECE was recalculated. These analyses used the three additional ResNet-18 runs, with statistics averaged across runs, and were secondary and descriptive.

### 2.4 Post hoc follow-up recalibration

To test whether a small amount of labeled follow-up data could correct IRF miscalibration without retraining, we performed a post hoc, patient-separated recalibration analysis with the reference model. Within each outer test fold, each patient was left out in turn, and a recalibration map was fitted on the follow-up predictions and labels of the other patients scored by the same fold model, then applied to the left-out patient. No patient therefore contributed to both fitting and evaluation, and every patient received an out-of-sample recalibrated prediction. Patients were given equal total weight in fitting, whether they contributed one eye or two.

We compared the unchanged probabilities (baseline temperature scaling only) with three follow-up maps: temperature scaling, intercept-only recalibration, and logistic recalibration with both intercept and slope. The primary comparison was the difference in IRF log loss between logistic recalibration and unchanged predictions; ECE and Brier score were secondary. CIs came from 2,000 patient-level bootstrap resamples and are conditional on the trained models and the cross-fitted maps.

### 2.5 Analysis plan and deviations

An analysis plan written before model training was archived with the code but not publicly registered. It specified the biomarkers, the ResNet-18 architecture, ECE as the primary outcome, and a decision rule: the primary result would be met if the CI for the ECE difference lay above zero for at least one treatment-responsive biomarker and included zero for both comparison biomarkers. The original run (ResNet-18 run 1 in this paper), analyzed as planned with 1,000 eye-level bootstrap resamples, met this rule. Because its pretrained initialization could not be verified, we then retrained the reference model on the same splits with verified ImageNet weights, non-wrapping translations, and clamped brightness changes, and we report the original run as a robustness model. Patient-level resampling, the calibration intercept and slope, the threshold metrics, the score decomposition, the volume-level comparison, and the recalibration analysis were added after the plan and are exploratory. Supplementary Table S4 lists all deviations.

## 3 Results

The study included 96 eyes of 87 patients (Table 1). At baseline, median best-corrected visual acuity was 84 letters in PRIME and 68 letters in TREX-DME, and median central subfield thickness was 273 *µ*m and 479 *µ*m, respectively. The last labeled visit was at a median of week 104 in PRIME and visit 15 in TREX-DME (interquartile range, visits 11–22). Age, sex, and ethnicity are not included in the public dataset.

**Table 1:** Cohort characteristics and biomarker prevalence at the first (baseline) and last (follow-up) labeled visits.

| Characteristic | All | PRIME | TREX-DME |
|---|---|---|---|
| Patients, n | 87 | 40 | 47 |
| Eyes, n | 96 | 40 | 56 |
| Baseline BCVA, letters, median (IQR)* | 75 (66–82) | 84 (79–89) | 68 (62–75) |
| Baseline CST, µm, median (IQR)* | 338 (276–505) | 273 (256–286) | 479 (370–549) |
| Last labeled visit, median (IQR)† | — | Week 104 (52–104) | Visit 15 (11–22) |
| **B-scan-level biomarker prevalence** |  |  |  |
| IRF-positive B-scans, baseline → follow-up, % | 58.0 → 28.9 | 30.8 → 17.2 | 77.4 → 37.3 |
| DRT/ME-positive B-scans, baseline → follow-up, % | 47.9 → 15.9 | 18.0 → 6.4 | 69.4 → 22.7 |
| IRHRF-positive B-scans, baseline → follow-up, % | 77.1 → 57.7 | 69.6 → 51.9 | 82.4 → 61.8 |
| FAVF-positive B-scans, baseline → follow-up, %‡ | 57.5 → 53.5 | 51.2 → 44.0 | 62.1 → 60.3 |
| PAVF-positive B-scans, baseline → follow-up, %‡ | 32.3 → 31.2 | 30.6 → 30.1 | 33.6 → 32.0 |
| **Eye-level biomarker prevalence** |  |  |  |
| Eyes positive for IRF, baseline → follow-up, n | 92 → 82 | 36 → 29 | 56 → 53 |
| Eyes positive for DRT/ME, baseline → follow-up, n | 70 → 44 | 16 → 10 | 54 → 34 |
| Eyes positive for IRHRF, baseline → follow-up, n | 96 → 96 | 40 → 40 | 56 → 56 |

\*At the first labeled visit, one value per eye. †PRIME visits are recorded in weeks and TREX-DME visits by visit number, so the trials are not pooled. ‡Follow-up excludes B-scans with missing labels (FAVF, 3; PAVF, 6). BCVA, best-corrected visual acuity (letters); CST, central subfield thickness; IQR, interquartile range.

Between the first and last labeled visits, the proportion of IRF-positive B-scans fell from 58.0% to 28.9%, that of DRT/ME from 47.9% to 15.9%, and that of IRHRF from 77.1% to 57.7%. The comparison biomarkers changed little (FAVF, 57.5% to 53.5%; PAVF, 32.3% to 31.2%). The fall in IRF was larger in TREX-DME (77.4% to 37.3%) than in PRIME (30.8% to 17.2%).

### 3.1 IRF probabilities were too high at follow-up, although ranking was largely preserved

IRF was well calibrated at baseline but not at follow-up: ECE rose from 0.037 to 0.083 (difference, 0.047; 95% CI, 0.016 to 0.075; Table 2). The model overpredicted. Observed IRF frequencies lay below the diagonal across most of the probability range (Figure 2), the calibration intercept fell from −0.31 to −0.80, and the mean prediction error rose from 0.027 to 0.083. The calibration slope did not change clearly (difference, 0.02; 95% CI, −0.15 to 0.17). AUROC remained high but fell modestly, from 0.952 to 0.923 (difference, −0.029; 95% CI, −0.054 to −0.009).

**Table 2:** Calibration and discrimination of the reference model at baseline and follow-up. Differences are follow-up minus baseline, with 95% patient-bootstrap CIs.

| Biomarker | Measure | Baseline | Follow-up | Difference (95% CI) |
|---|---|---|---|---|
| IRF | ECE | 0.037 | 0.083 | 0.047 (0.016 to 0.075) |
|  | AUROC | 0.952 | 0.923 | −0.029 (−0.054 to −0.009) |
|  | Brier score | 0.085 | 0.098 | 0.013 (−0.004 to 0.030) |
|  | Calibration intercept | −0.31 | −0.80 | −0.49 (−0.82 to −0.14) |
| DRT/ME | ECE | 0.015 | 0.051 | 0.035 (0.007 to 0.052) |
|  | AUROC | 0.970 | 0.942 | −0.028 (−0.054 to −0.006) |
|  | Brier score | 0.066 | 0.067 | 0.001 (−0.020 to 0.022) |
|  | Calibration intercept | −0.22 | −0.76 | −0.55 (−1.04 to −0.11) |
| IRHRF | ECE | 0.033 | 0.062 | 0.030 (−0.006 to 0.055) |
|  | AUROC | 0.877 | 0.786 | −0.092 (−0.134 to −0.051) |
|  | Brier score | 0.117 | 0.190 | 0.073 (0.049 to 0.099) |
|  | Calibration intercept | 0.22 | −0.11 | −0.32 (−0.63 to −0.01) |
| FAVF | ECE | 0.037 | 0.067 | 0.029 (−0.021 to 0.085) |
|  | AUROC | 0.883 | 0.804 | −0.079 (−0.151 to −0.010) |
|  | Brier score | 0.128 | 0.179 | 0.051 (0.009 to 0.094) |
|  | Calibration intercept | −0.05 | −0.39 | −0.34 (−0.80 to 0.10) |
| PAVF | ECE | 0.055 | 0.042 | −0.014 (−0.050 to 0.023) |
|  | AUROC | 0.843 | 0.811 | −0.032 (−0.092 to 0.028) |
|  | Brier score | 0.148 | 0.157 | 0.009 (−0.019 to 0.035) |
|  | Calibration intercept | −0.30 | −0.24 | 0.07 (−0.27 to 0.41) |

**Figure 2:**
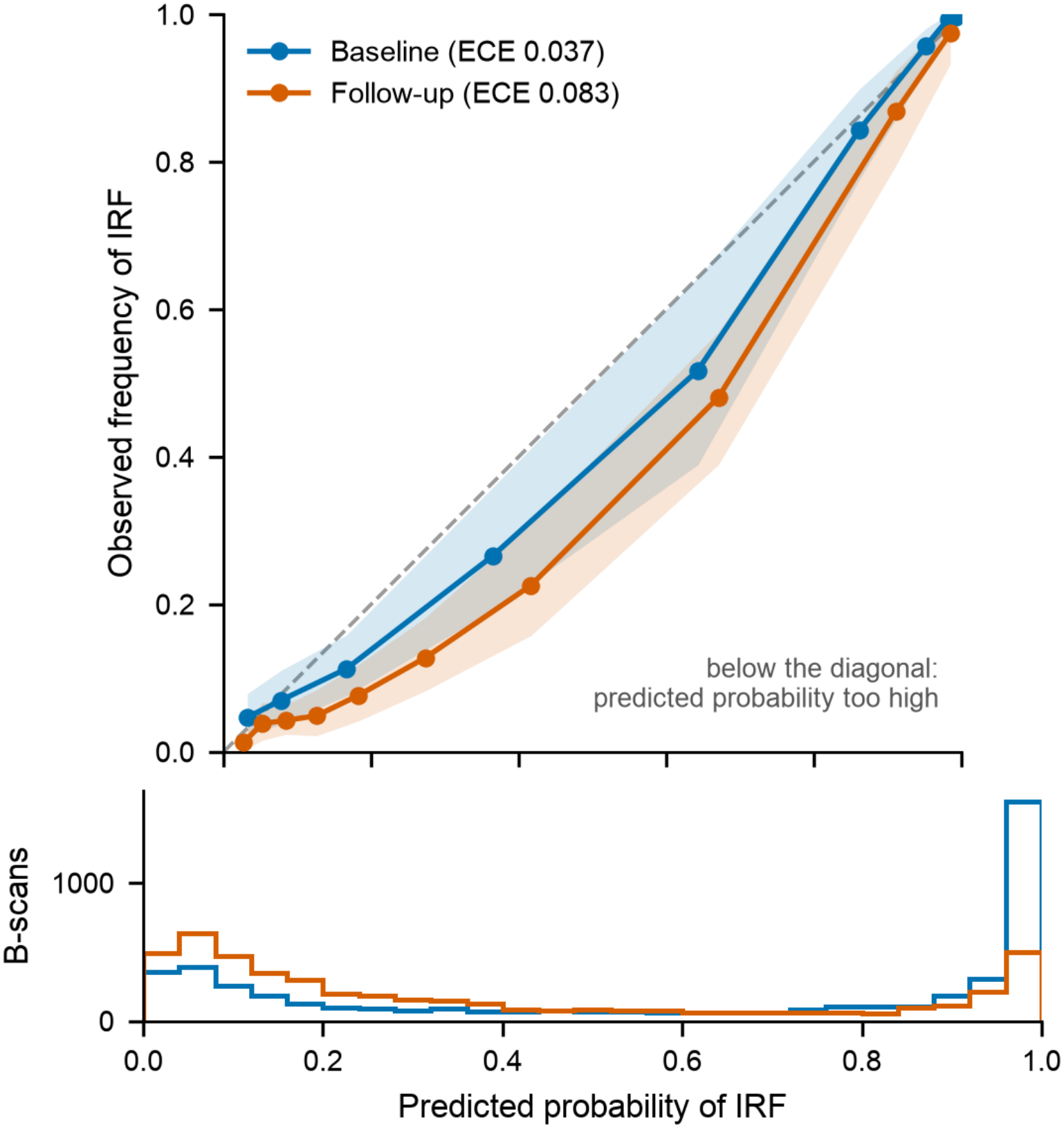
IRF probabilities were too high at follow-up. Reliability diagram of the reference model at baseline (blue) and follow-up (orange). Points show the observed frequency of IRF in 10 bins containing equal numbers of B-scans; shaded bands are 95% patient-bootstrap CIs (2,000 resamples). Points below the dashed diagonal indicate overprediction. The lower panel shows the distribution of predicted probabilities. n = 4,704 B-scans per visit from 96 eyes of 87 patients.

DRT/ME showed a similar pattern in the reference model: ECE increased from 0.015 to 0.051 (difference, 0.035; 95% CI, 0.007 to 0.052), and AUROC decreased from 0.970 to 0.942. For IRHRF, ECE also increased (difference, 0.030), but the CI included zero; IRHRF had the largest fall in AUROC, from 0.877 to 0.786 (Supplementary Figure S2).

For the comparison biomarkers, ECE changes were compatible with no difference (FAVF, 0.029; 95% CI, −0.021 to 0.085; PAVF, −0.014; 95% CI, −0.050 to 0.023). Performance did not stay entirely stable for these biomarkers, however: for FAVF, AUROC fell from 0.883 to 0.804 and the Brier score rose from 0.128 to 0.179 (Table 2). Some deterioration at follow-up was therefore not limited to the treatment-responsive biomarkers.

### 3.2 More IRF-positive B-scans were missed at the 0.5 threshold

At a threshold of 0.5, IRF sensitivity fell from 0.914 at baseline to 0.812 at follow-up (difference, −0.102; 95% CI, −0.160 to −0.055; Table 3). The share of IRF-positive B-scans classified as negative therefore rose from about 1 in 12 to nearly 1 in 5. PPV also fell, from 0.886 to 0.755, whereas specificity rose modestly, from 0.837 to 0.893.

**Table 3:** Performance of the reference model at a probability threshold of 0.5, and mean scores by reference class. Differences are follow-up minus baseline, with 95% patient-bootstrap CIs.

| Biomarker | Measure | Baseline | Follow-up | Difference (95% CI) |
|---|---|---|---|---|
| IRF | Sensitivity | 0.914 | 0.812 | −0.102 (−0.160 to −0.055) |
|  | Specificity | 0.837 | 0.893 | 0.055 (0.006 to 0.112) |
|  | PPV | 0.886 | 0.755 | −0.131 (−0.205 to −0.068) |
|  | NPV | 0.876 | 0.921 | 0.045 (0.013 to 0.080) |
|  | Mean score, positive B-scans | 0.874 | 0.776 | −0.099 (−0.148 to −0.057) |
|  | Mean score, negative B-scans | 0.238 | 0.209 | −0.029 (−0.062 to 0.004) |
| DRT/ME | Sensitivity | 0.910 | 0.735 | −0.174 (−0.275 to −0.101) |
|  | Specificity | 0.915 | 0.946 | 0.031 (0.000 to 0.061) |
|  | PPV | 0.908 | 0.719 | −0.189 (−0.315 to −0.096) |
|  | NPV | 0.917 | 0.950 | 0.033 (0.000 to 0.070) |
|  | Mean score, positive B-scans | 0.874 | 0.710 | −0.163 (−0.242 to −0.098) |
|  | Mean score, negative B-scans | 0.145 | 0.115 | −0.030 (−0.058 to −0.004) |
| IRHRF | Sensitivity | 0.892 | 0.777 | −0.115 (−0.164 to −0.072) |
|  | Specificity | 0.592 | 0.621 | 0.028 (−0.065 to 0.120) |
|  | PPV | 0.881 | 0.736 | −0.144 (−0.202 to −0.090) |
|  | NPV | 0.620 | 0.672 | 0.052 (−0.019 to 0.122) |
|  | Mean score, positive B-scans | 0.835 | 0.711 | −0.124 (−0.159 to −0.092) |
|  | Mean score, negative B-scans | 0.451 | 0.435 | −0.016 (−0.066 to 0.036) |
| FAVF | Sensitivity | 0.887 | 0.879 | −0.009 (−0.060 to 0.045) |
|  | Specificity | 0.736 | 0.603 | −0.133 (−0.249 to −0.026) |
|  | PPV | 0.820 | 0.718 | −0.102 (−0.186 to −0.016) |
|  | NPV | 0.828 | 0.812 | −0.016 (−0.108 to 0.071) |
|  | Mean score, positive B-scans | 0.785 | 0.759 | −0.027 (−0.068 to 0.014) |
|  | Mean score, negative B-scans | 0.305 | 0.394 | 0.089 (0.008 to 0.172) |
| PAVF | Sensitivity | 0.645 | 0.548 | −0.097 (−0.191 to −0.006) |
|  | Specificity | 0.862 | 0.869 | 0.006 (−0.058 to 0.069) |
|  | PPV | 0.691 | 0.654 | −0.037 (−0.165 to 0.088) |
|  | NPV | 0.836 | 0.809 | −0.026 (−0.076 to 0.023) |
|  | Mean score, positive B-scans | 0.596 | 0.544 | −0.052 (−0.106 to −0.001) |
|  | Mean score, negative B-scans | 0.262 | 0.262 | 0.000 (−0.042 to 0.038) |

Sensitivity also fell for DRT/ME (difference, −0.174) and IRHRF (−0.115), with lower PPV. For the comparison biomarkers, FAVF sensitivity did not change clearly (difference, −0.009; 95% CI, −0.060 to 0.045), but FAVF specificity fell from 0.736 to 0.603, and PAVF sensitivity fell from 0.645 to 0.548. Averaged across the three additional ResNet-18 runs, the results were similar to those of the reference model; for IRF, sensitivity fell from 0.901 to 0.795.

### 3.3 The model overestimated IRF extent within each volume at follow-up

Summing the B-scan probabilities within each volume showed the same overprediction at the volume level (Figure 3). At baseline, the model’s expected number of IRF-positive B-scans exceeded the observed number by a mean of 1.3 B-scans per volume (95% CI, 0.0 to 2.8); at follow-up, the excess was 4.1 B-scans (95% CI, 2.6 to 5.7). Between visits, the observed number of IRF-positive B-scans fell by a mean of 14.2 per volume, whereas the expected number fell by 11.5, so the model captured about 81% (95% CI, 72% to 90%) of the observed reduction in IRF extent.

**Figure 3:**
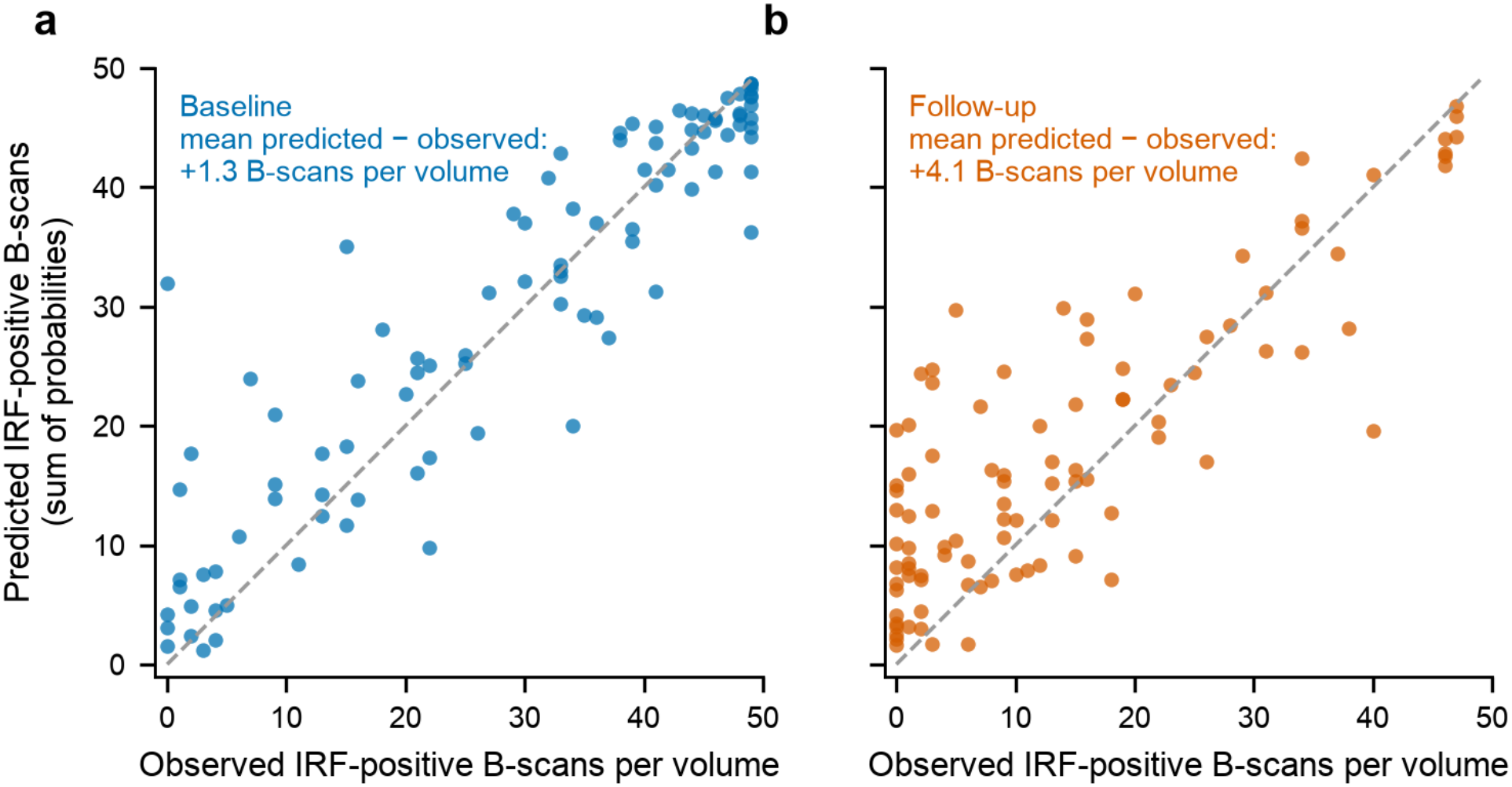
The model overestimated IRF extent at follow-up. For each of the 96 volumes, the expected number of IRF-positive B-scans (sum of the 49 B-scan probabilities) is plotted against the observed number at baseline (a) and follow-up (b). Points above the dashed line indicate overestimation. Mean differences are shown in each panel; 95% CIs are given in the text.

### 3.4 Falling prevalence explains the overprediction but not the lower scores of fluid-positive scans

Under pure label shift, a fall in prevalence alone produces overprediction, while the scores of positive and negative scans stay the same. The scores of reference-positive B-scans did not stay the same. For IRF, their mean score fell from 0.874 at baseline to 0.776 at follow-up (difference, −0.099; 95% CI, −0.148 to −0.057; Figure 4); it also fell for DRT/ME (0.874 to 0.710) and IRHRF (0.835 to 0.711). Scores of reference-negative B-scans changed little (IRF, 0.238 to 0.209; Table 3). To the model, IRF-positive scans at follow-up therefore looked less typical of the positive class than those at baseline.

**Figure 4:**
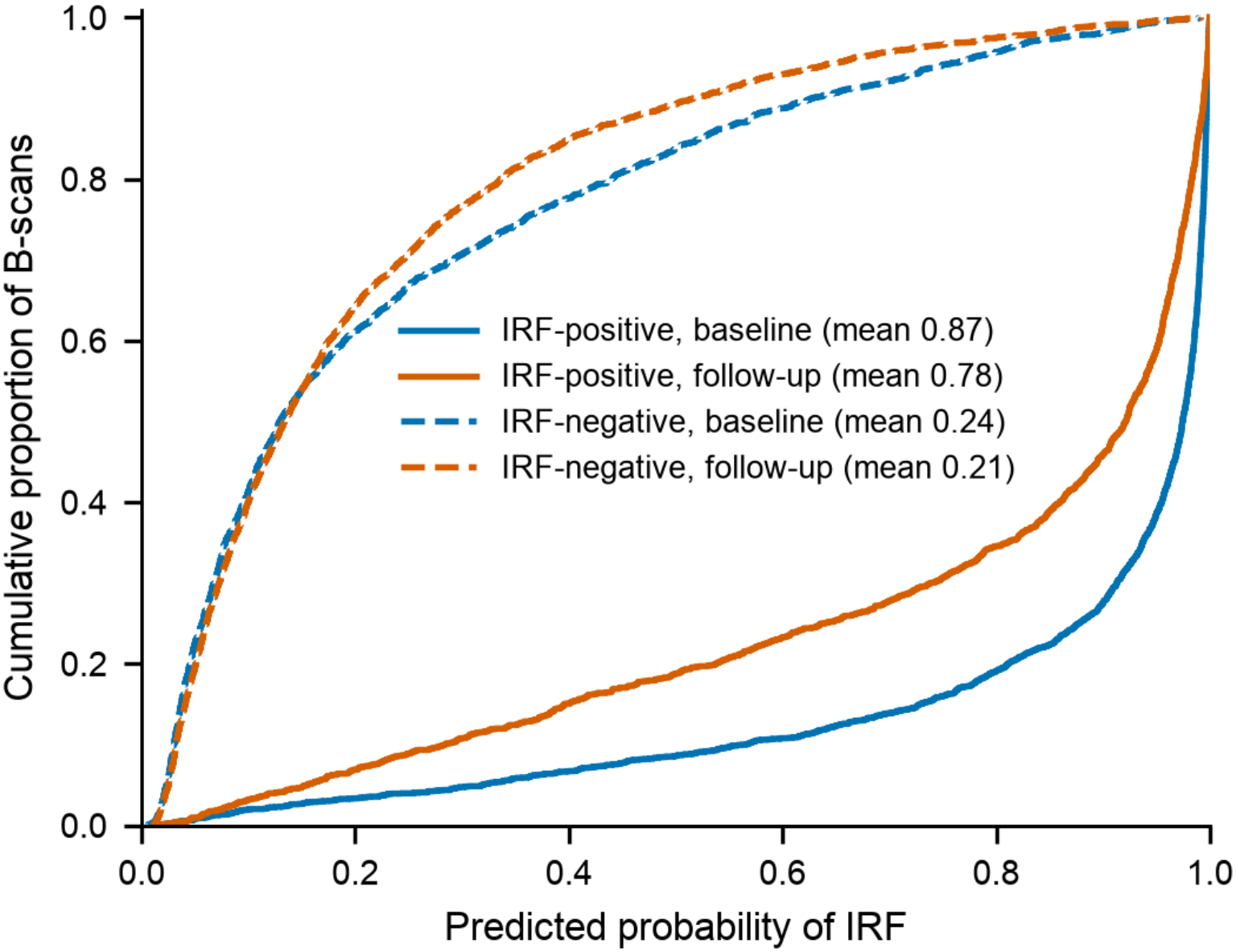
IRF-positive B-scans received lower scores at follow-up. Cumulative distribution of the predicted IRF probability for reference-positive (solid) and reference-negative (dashed) B-scans at baseline (blue) and follow-up (orange); a curve shifted to the left indicates lower scores. Means are given in the legend. Reference model; IRF-positive B-scans, n = 2,727 at baseline and 1,361 at follow-up.

In the three additional ResNet-18 runs, IRF mean prediction error increased by 0.061 (95% CI, 0.028 to 0.093). The fall in prevalence contributed 0.094 (95% CI, 0.074 to 0.118), more than the whole increase, and the lower scores of positive scans gave a class-conditional component of −0.034 (95% CI, −0.060 to −0.009) that partly offset it. For IRHRF, the two components were similar in size but opposite in sign (0.118 and −0.098). The overprediction itself is therefore explained by the change in prevalence, but the nonzero class-conditional component shows that the shift was not a change in prevalence alone.

Consistent with this, label-shift corrections did not restore calibration in the same runs. For IRF, follow-up ECE was 0.062 before correction, 0.074 after MLLS, and 0.094 after BBSE; for IRHRF, it rose from 0.055 to 0.331 and 0.359, respectively (Supplementary Table S2). Even a correction using the true follow-up prevalence, which would not be known in practice, reduced IRF ECE only to 0.046.

### 3.5 Recalibration with labeled follow-up scans corrected IRF calibration

Patient-separated recalibration with labeled follow-up data improved the IRF probabilities without retraining the model (Figure 5). Log loss fell from 0.325 with unchanged predictions to 0.291 with logistic recalibration (difference, −0.034; 95% CI, −0.061 to −0.006) and to 0.287 with intercept-only recalibration (difference, −0.039; 95% CI, −0.065 to −0.011). ECE fell from 0.083 to 0.012 and 0.015, and the Brier score from 0.098 to 0.085 and 0.084, respectively. Follow-up temperature scaling reduced ECE slightly (difference, −0.011; 95% CI, −0.017 to −0.006) but did not clearly improve log loss (difference, 0.002; 95% CI, −0.007 to 0.011). AUROC was similar across methods. Because intercept-only and logistic recalibration performed similarly, most of the correctable error at follow-up appears to be a shift in the overall level of the probabilities rather than in their spread.

**Figure 5:**
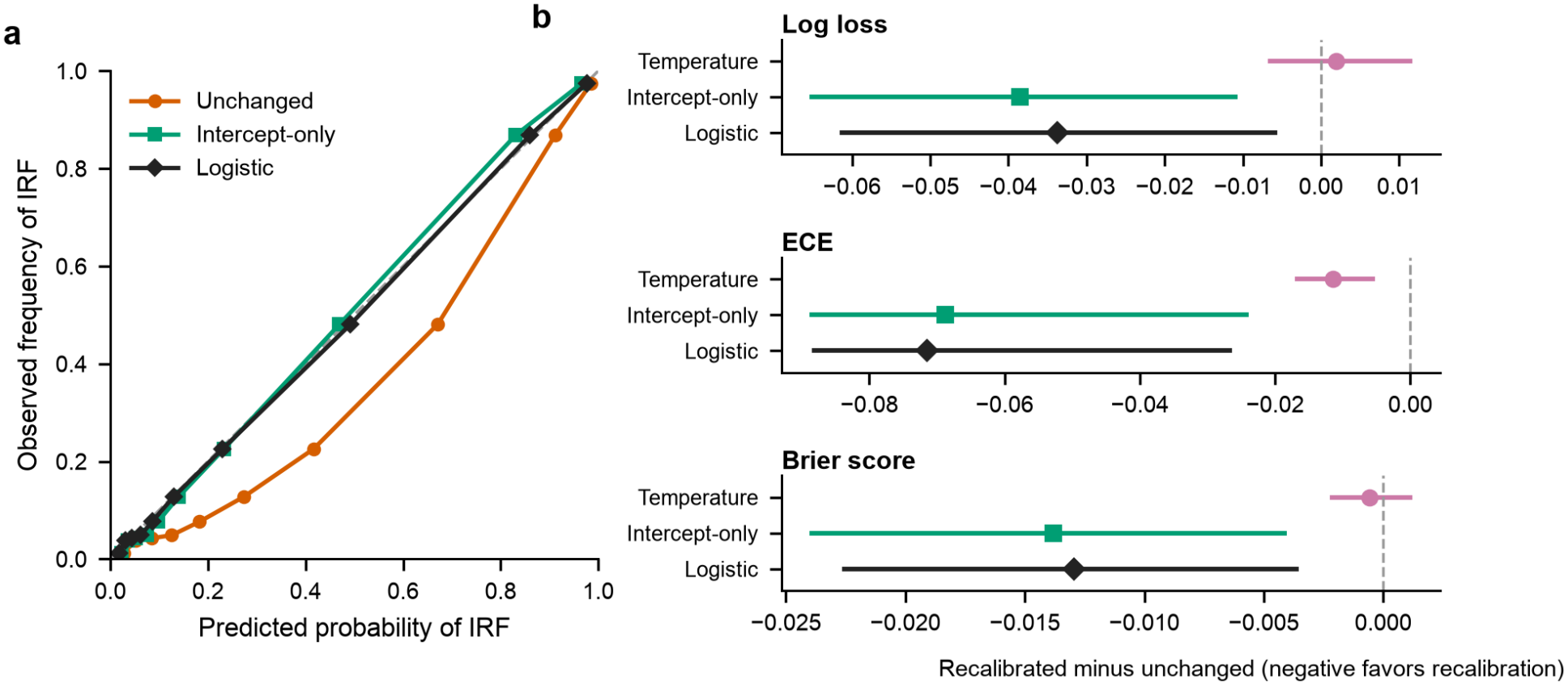
Recalibration with labeled follow-up scans corrected IRF calibration. (a) Reliability diagram (10 equal-count bins) for unchanged follow-up predictions and for leave-one-patient-out intercept-only and logistic recalibration; the dashed line marks perfect calibration. (b) Change in log loss, ECE, and Brier score for each follow-up recalibration method relative to unchanged predictions; points are estimates and lines are 95% patient-bootstrap CIs. Negative values favor recalibration. n = 4,704 follow-up B-scans from 87 patients.

### 3.6 The IRF result was consistent across models and came mainly from TREX-DME

In the prespecified analysis of the original run (ResNet-18 run 1, 1,000 eye-level resamples), ECE increased for IRF (difference, 0.045; 95% CI, 0.014 to 0.068) and IRHRF (0.036; 95% CI, 0.006 to 0.059) but not clearly for DRT/ME (0.008; 95% CI, −0.015 to 0.028), and the CIs for both comparison biomarkers included zero, so the prespecified decision rule was met.

With patient-level resampling, IRF ECE increased in all five trained models, by 0.030 to 0.047, and the CI excluded zero in four of them (Supplementary Figure S1 and Table S1). IRF AUROC fell in all five models, by 0.03 to 0.05. Results for the other treatment-responsive biomarkers were less consistent: the DRT/ME increase seen in the reference model had a CI excluding zero in none of the other four models, and the IRHRF CI excluded zero in two of them.

The IRF result was similar with 10 or 20 bins (differences, 0.049 and 0.047) and after excluding eyes with an early last labeled visit (0.047; 95% CI, 0.012 to 0.076). By trial, the increase was larger in TREX-DME (0.071; 95% CI, 0.033 to 0.108), where IRF prevalence fell more, than in PRIME, where it was small and imprecise (0.008; 95% CI, −0.041 to 0.047).

## 4 Discussion

A classifier calibrated on baseline OCT scans did not keep reliable IRF probabilities at follow-up in the same eyes. Calibration error more than doubled, the model overpredicted, and at a 0.5 threshold sensitivity and PPV fell by about 10 and 13 percentage points, while AUROC fell only modestly and stayed above 0.92. Within each volume, the model’s estimate of IRF extent fell by only about four-fifths of the observed reduction. The increase in IRF calibration error was seen in all five trained models and in the sensitivity analyses, but it came mainly from TREX-DME; the change in PRIME was small. For DRT/ME and IRHRF, results were less consistent across models.

Loss of calibration with relatively stable discrimination has been reported for clinical prediction models over calendar time [11, 12]. Those studies compared different patient groups, whereas we followed the same eyes through treatment. This design removes differences between populations but ties the change to treatment and disease stage. Earlier longitudinal retinal-imaging studies used serial scans to predict progression or future activity [13, 14, 15]. Our classifiers assessed one B-scan at a time, so the deterioration is not a failure to predict progression: the same kind of probability was less well calibrated later in treatment. The OLIVES authors reported that performance transfers imperfectly between visits [16]; our paired analysis adds the effect on probability reliability and its consequences at a fixed threshold.

The fall in prevalence was enough to explain the overprediction, but it was not the only change. IRF-positive B-scans received lower scores at follow-up (mean, 0.874 to 0.776), possibly because residual fluid was smaller or less conspicuous; we did not measure fluid size, so this explanation remains untested. The lower scores partly offset the overprediction, but they reduced sensitivity and broke the assumption on which MLLS and BBSE rely, namely that positive and negative scans look the same at both visits. This is why these prevalence-based corrections did not improve calibration and sometimes made it worse. It does not mean that these methods fail in general [26, 27, 28, 29], only that their assumption did not hold in this treated cohort.

Recalibration with labeled follow-up data from other patients largely corrected the problem. Intercept-only and logistic maps both improved log loss, ECE, and Brier score, and the intercept-only map was slightly better for log loss and Brier score, suggesting that most of the correctable error was a shift in the overall probability level. Temperature scaling changes how sharp the probabilities are but cannot move their overall level, which explains why it did not improve log loss. In this cohort, local recalibration with a small amount of labeled data worked better than prevalence-only adjustment.

The consequences depend on how a classifier is used. A system that only ranks B-scans for review may be little affected, because discrimination was largely preserved. A system that relies on probabilities or fixed thresholds, for example to flag persistent fluid, support retreatment decisions, or compare fluid extent across visits [10], is more exposed: in our data, it missed more fluid-positive B-scans and understated the reduction in fluid extent. Developers should therefore report calibration at follow-up rather than AUROC alone and, where needed, recalibrate with labeled follow-up data from patients outside the final test set. These findings concern the reliability of model probabilities during monitoring, not the diagnostic value of OCT biomarkers themselves. They show that evaluation at the intended clinical stage matters even when the patients, scanner, and clinical setting are unchanged.

The study has strengths: strict patient-level separation of training, validation, and test data; paired evaluation of the same eyes; a prespecified primary outcome; and public release of code and predictions. It also has limitations. The cohort was small (87 patients), came from one center, two trials, and one OCT platform, and was not tested on an external dataset. Treatment, follow-up duration, disease course, and possible differences in grading between visits cannot be separated, so the analysis shows that performance changed but not why. Each B-scan was labeled by one grader, repeatability was not measured, and graders may have known the visit order; some of the lower scores of follow-up positive scans could therefore reflect borderline fluid labeled as present rather than a change in the images. Performance also deteriorated for the comparison biomarker FAVF, which suggests that part of the change reflects visit-related factors beyond the treatment response, such as image quality or grading. Follow-up timing varied within and between trials, and the IRF effect came mainly from TREX-DME. Almost every eye was IRF-positive at baseline and every eye was IRHRF-positive at both visits, so eye-level specificity could not be assessed. Demographic data were unavailable.

The reference model was a single training run that was retrained, for the reasons given in Methods, after the prespecified run had been analyzed; that run met the same decision rule and is reported as a robustness model. The four supporting models came from an earlier pipeline in which initialization was not recorded, so they are not fully independent replications. Several secondary analyses were added after the analysis plan, no correction for multiple comparisons was applied, and the CIs do not include retraining variability. The recalibration analysis was post hoc, fitted each map on only 16–17 labeled follow-up patients, and used the same cohort and platform.

Future work should test these findings in larger multicenter longitudinal cohorts and on other devices, use repeated or masked grading at each visit, and relate model scores to measured fluid volume. Prespecified analyses across several independently trained models would give a firmer estimate of model-to-model variation. Two practical questions also remain: how much labeled follow-up data recalibration needs, and whether including treated follow-up scans in training would reduce the loss of calibration without separate recalibration.

In summary, an OCT biomarker classifier calibrated on baseline scans did not keep reliable IRF probabilities at follow-up, although discrimination remained high. Falling prevalence explained the overprediction, but fluid-positive scans also scored lower after treatment, so prevalence-based corrections did not repair calibration, whereas exploratory recalibration with labeled follow-up data did. AI systems for treatment monitoring should be evaluated, and recalibrated where needed, at the follow-up stage at which they will be used.

## Declarations

### Data availability

The OLIVES dataset used in this study is publicly available on Zenodo at https://doi.org/10.5281/zenodo.7105232 under its stated license. Derived study data, including the patient-grouped cross-validation fold assignments and saved out-of-fold model predictions, are available at https://github.com/Panhwar-hub/Trustworthiness-of-OCT-biomarker-models-under-treatment-induced-shift-OLIVES- under the CC BY 4.0 license.

### Code availability

All scripts for data preprocessing, model training, temperature scaling, statistical evaluation, and figure generation are available at https://github.com/Panhwar-hub/Trustworthiness-of-OCT-biomarker-models-under-treatment-induced-shift-OLIVES- under the MIT license.

### Ethics approval and consent to participate

This study was a retrospective secondary analysis of a publicly available, de-identified dataset (OLIVES) derived from the PRIME and TREX-DME clinical trials. Ethical approval and informed consent for the original trials are described in the OLIVES publication [16]; separate institutional review board approval and informed consent were not required for this analysis.

### Funding

The authors received no specific funding for this work.

### Competing interests

Parvez Ali is employed by deepeye medical, a company operating in retinal imaging and artificial intelligence. This study was conducted independently using a publicly available dataset. deepeye medical provided no funding, data, code, equipment, or other resources and had no role in the study design, analysis, interpretation, manuscript preparation, or decision to submit. The views expressed are solely those of the authors. Sajad Ali declares no competing interests.

### Author contributions

Parvez Ali conceived and designed the study, performed the data preprocessing, model training, and statistical analyses, generated the figures and tables, and drafted the manuscript. Sajad Ali assisted with formatting, manuscript review, and editing. Both authors read and approved the final manuscript.

### Generative AI disclosure

Generative AI tools provided limited assistance with portions of the analysis and figure code, language editing, and manuscript preparation. The authors independently reviewed, tested, and validated the code, statistical outputs, figures, references, and final manuscript and take full responsibility for the work. No AI system was credited as an author.

## Acknowledgments

The authors thank the creators of the OLIVES dataset and the investigators and participants of the PRIME and TREX-DME trials for making these data publicly available.

## Supplementary Material

**Figure S1:**
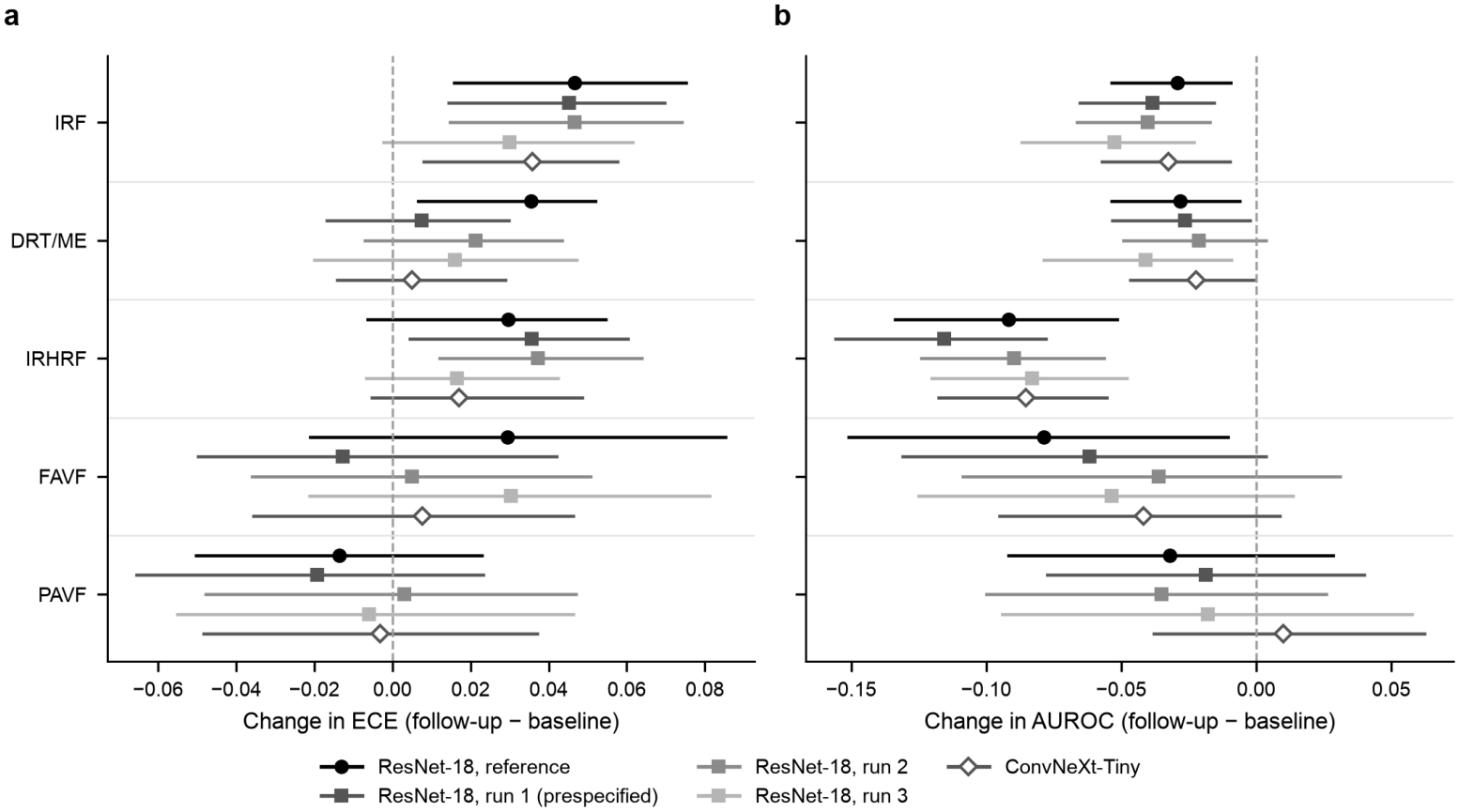
Change in calibration and discrimination across five trained models. Follow-up minus baseline differences in ECE (a; positive values indicate worse calibration) and AUROC (b; negative values indicate lower discrimination) for the reference model and four robustness models. Lines are 95% paired patient-bootstrap CIs. Run 1 is the original, prespecified run; runs 1–3 and ConvNeXt-Tiny come from the earlier pipeline.

**Figure S2:**
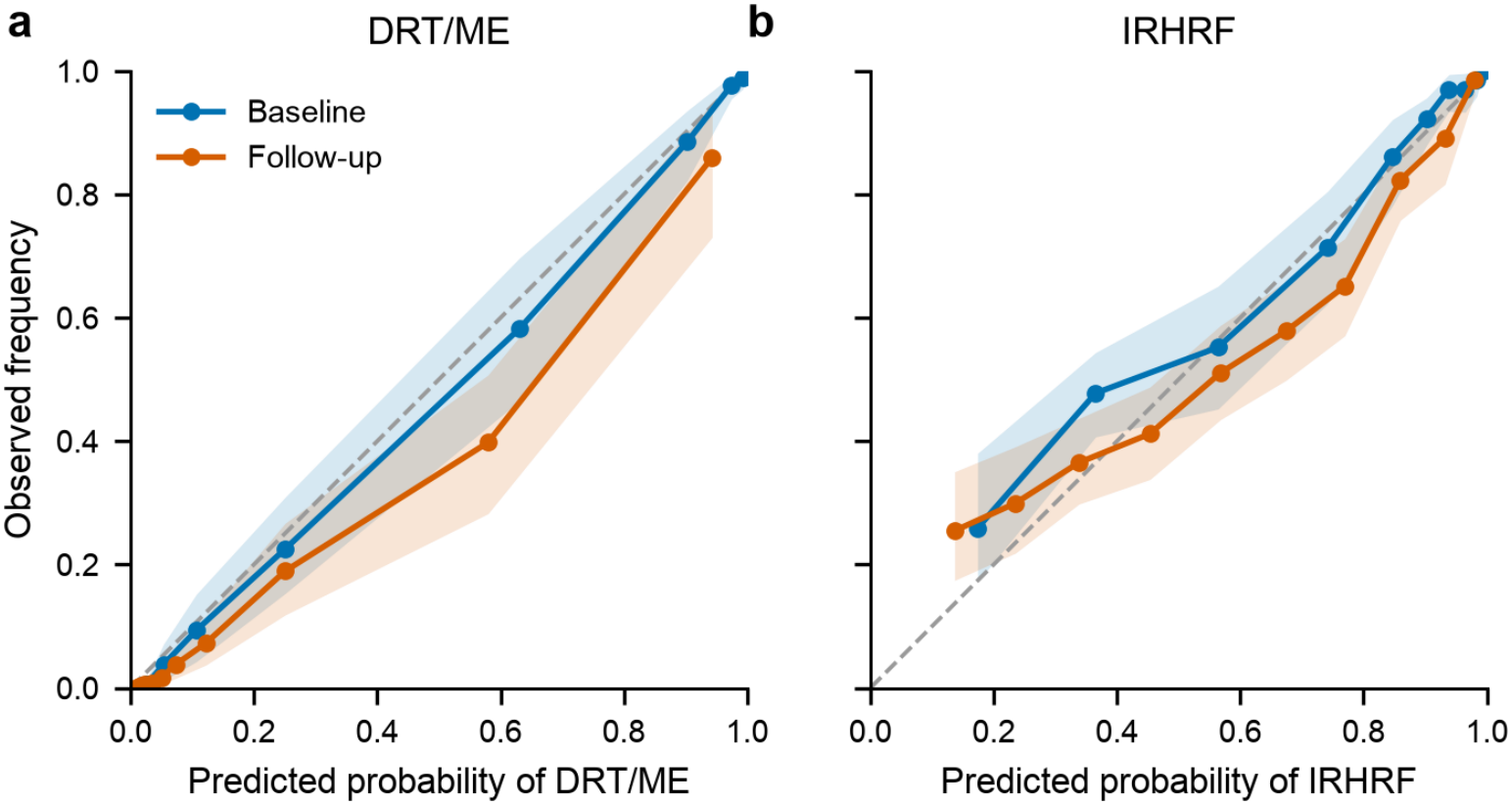
Reliability diagrams for DRT/ME and IRHRF. Reference model at baseline (blue) and follow-up (orange); 10 equal-count bins with 95% patient-bootstrap bands. Points below the dashed diagonal indicate overprediction.

**Table S1:** Change in ECE (follow-up minus baseline) across models and sensitivity analyses. Values are differences with 95% patient-bootstrap CIs.

| Analysis | IRF | DRT/ME | IRHRF | FAVF | PAVF |
|---|---|---|---|---|---|
| Reference ResNet-18 | 0.047 (0.016 to 0.075) | 0.035 (0.007 to 0.052) | 0.030 (−0.006 to 0.055) | 0.029 (−0.021 to 0.085) | −0.014 (−0.050 to 0.023) |
| ResNet-18, run 1 (prespecified) | 0.045 (0.014 to 0.070) | 0.008 (−0.017 to 0.030) | 0.036 (0.004 to 0.060) | −0.013 (−0.050 to 0.042) | −0.019 (−0.065 to 0.023) |
| ResNet-18, run 2 | 0.047 (0.015 to 0.074) | 0.021 (−0.007 to 0.043) | 0.037 (0.012 to 0.064) | 0.005 (−0.036 to 0.051) | 0.003 (−0.048 to 0.047) |
| ResNet-18, run 3 | 0.030 (−0.002 to 0.062) | 0.016 (−0.020 to 0.047) | 0.017 (−0.007 to 0.042) | 0.030 (−0.021 to 0.081) | −0.006 (−0.055 to 0.046) |
| ConvNeXt-Tiny | 0.036 (0.008 to 0.058) | 0.005 (−0.014 to 0.029) | 0.017 (−0.005 to 0.049) | 0.008 (−0.036 to 0.046) | −0.003 (−0.048 to 0.037) |
| Mean of ResNet-18 runs 1–3 | 0.041 (0.013 to 0.064) | 0.015 (−0.010 to 0.036) | 0.030 (0.010 to 0.048) | 0.008 (−0.025 to 0.046) | −0.007 (−0.047 to 0.029) |
| Reference: PRIME only | 0.008 (−0.041 to 0.047) | 0.013 (−0.028 to 0.042) | 0.030 (−0.025 to 0.086) | 0.059 (−0.038 to 0.142) | −0.015 (−0.092 to 0.054) |
| Reference: TREX-DME only | 0.071 (0.033 to 0.108) | 0.041 (0.008 to 0.065) | 0.030 (−0.008 to 0.056) | 0.007 (−0.029 to 0.076) | −0.037 (−0.057 to 0.026) |
| Reference: early final visits ex-cluded | 0.047 (0.012 to 0.076) | 0.032 (0.003 to 0.054) | 0.041 (0.000 to 0.065) | 0.037 (−0.018 to 0.109) | −0.016 (−0.054 to 0.026) |
| Reference: ECE calculated with 10 bins | 0.049 (0.015 to 0.076) | 0.035 (0.006 to 0.053) | 0.029 (−0.006 to 0.056) | 0.029 (−0.021 to 0.088) | −0.011 (−0.052 to 0.025) |
| Reference: ECE calculated with 20 bins | 0.047 (0.015 to 0.074) | 0.033 (0.005 to 0.049) | 0.029 (−0.005 to 0.053) | 0.028 (−0.020 to 0.085) | −0.018 (−0.049 to 0.023) |

**Table S2:** Follow-up ECE before and after label-shift correction.

| **Biomarker** | **No correction** | **MLLS** | **BBSE** | **True follow-up prevalence\*** |
|---|---|---|---|---|
| IRF | 0.062 | 0.074 | 0.094 | 0.046 |
| DRT/ME | 0.038 | 0.066 | 0.067 | 0.044 |
| IRHRF | 0.055 | 0.331 | 0.359 | 0.137 |
| FAVF | 0.058 | 0.123 | 0.068 | 0.061 |
| PAVF | 0.072 | 0.235 | 0.085 | 0.070 |

Values are averaged over the three additional ResNet-18 runs, so uncorrected values differ from those of the reference model in Table 2. \*Correction with the observed follow-up prevalence, which would not be available in practice.

**Table S3:**
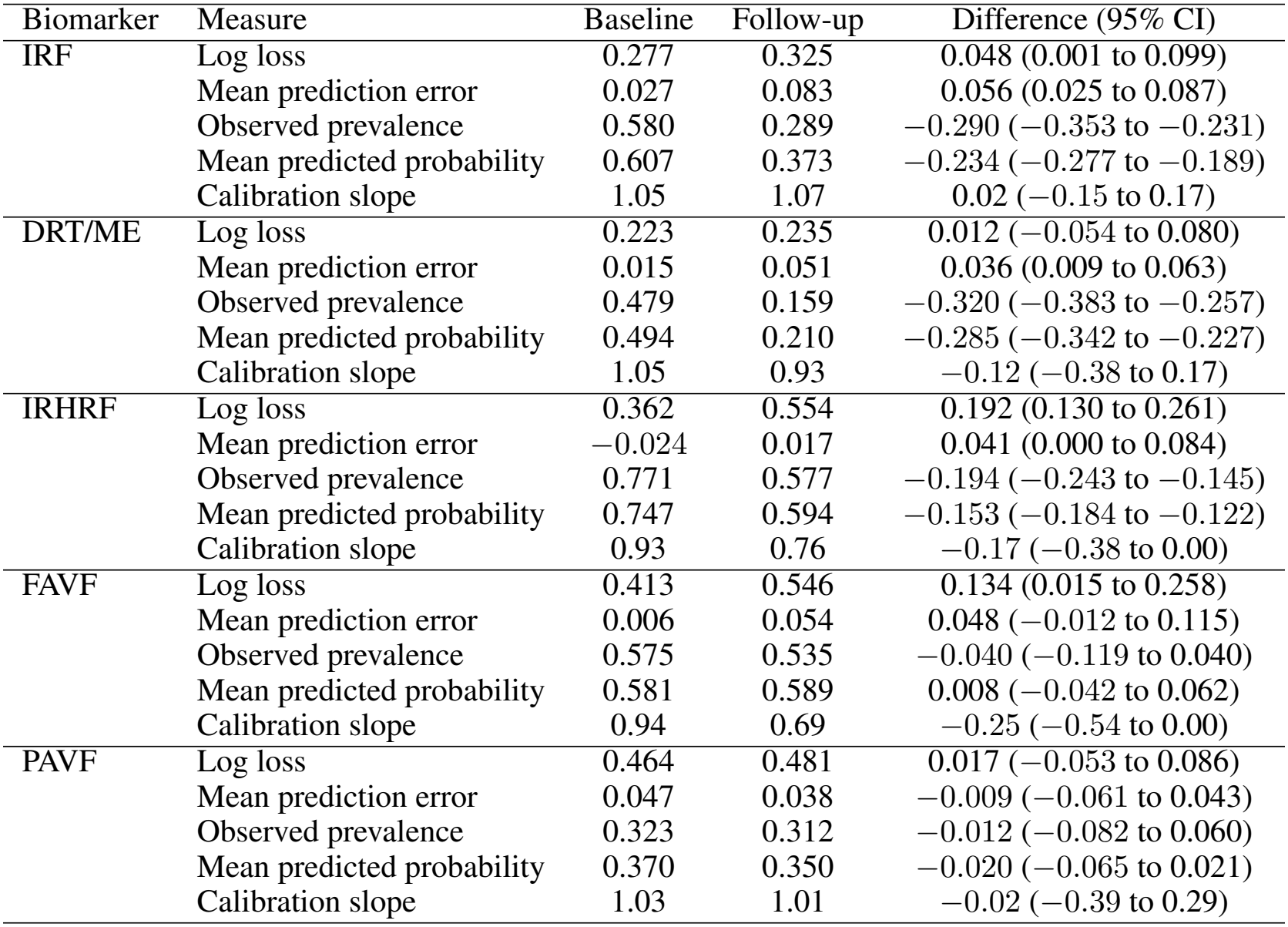
Additional probability measures for the reference model. Differences are follow-up minus baseline, with 95% patient-bootstrap CIs.

| Biomarker | Measure | Baseline | Follow-up | Difference (95% CI) |
|---|---|---|---|---|
| IRF | Log loss | 0.277 | 0.325 | 0.048 (0.001 to 0.099) |
|  | Mean prediction error | 0.027 | 0.083 | 0.056 (0.025 to 0.087) |
|  | Observed prevalence | 0.580 | 0.289 | −0.290 (−0.353 to −0.231) |
|  | Mean predicted probability | 0.607 | 0.373 | −0.234 (−0.277 to −0.189) |
|  | Calibration slope | 1.05 | 1.07 | 0.02 (−0.15 to 0.17) |
| DRT/ME | Log loss | 0.223 | 0.235 | 0.012 (−0.054 to 0.080) |
|  | Mean prediction error | 0.015 | 0.051 | 0.036 (0.009 to 0.063) |
|  | Observed prevalence | 0.479 | 0.159 | −0.320 (−0.383 to −0.257) |
|  | Mean predicted probability | 0.494 | 0.210 | −0.285 (−0.342 to −0.227) |
|  | Calibration slope | 1.05 | 0.93 | −0.12 (−0.38 to 0.17) |
| IRHRF | Log loss | 0.362 | 0.554 | 0.192 (0.130 to 0.261) |
|  | Mean prediction error | −0.024 | 0.017 | 0.041 (0.000 to 0.084) |
|  | Observed prevalence | 0.771 | 0.577 | −0.194 (−0.243 to −0.145) |
|  | Mean predicted probability | 0.747 | 0.594 | −0.153 (−0.184 to −0.122) |
|  | Calibration slope | 0.93 | 0.76 | −0.17 (−0.38 to 0.00) |
| FAVF | Log loss | 0.413 | 0.546 | 0.134 (0.015 to 0.258) |
|  | Mean prediction error | 0.006 | 0.054 | 0.048 (−0.012 to 0.115) |
|  | Observed prevalence | 0.575 | 0.535 | −0.040 (−0.119 to 0.040) |
|  | Mean predicted probability | 0.581 | 0.589 | 0.008 (−0.042 to 0.062) |
|  | Calibration slope | 0.94 | 0.69 | −0.25 (−0.54 to 0.00) |
| PAVF | Log loss | 0.464 | 0.481 | 0.017 (−0.053 to 0.086) |
|  | Mean prediction error | 0.047 | 0.038 | −0.009 (−0.061 to 0.043) |
|  | Observed prevalence | 0.323 | 0.312 | −0.012 (−0.082 to 0.060) |
|  | Mean predicted probability | 0.370 | 0.350 | −0.020 (−0.065 to 0.021) |
|  | Calibration slope | 1.03 | 1.01 | −0.02 (−0.39 to 0.29) |

**Table S4:** Deviations from the analysis plan.

| **Item** | **Analysis plan** | **This manuscript** |
|---|---|---|
| Registration | Local analysis plan; not publicly reg-istered | Reported as an unregistered local analysis plan |
| Primary model | Single ResNet-18 run using random seed 0 | The decision rule was met in the original run (ECE increased for IRF and IRHRF; both comparison-biomarker intervals in-cluded zero). The reference model was then retrained on the same splits with verified Im-ageNet weights, non-wrapping translations, and clamped brightness changes. The orig-inal run is reported as ResNet-18 run 1, a robustness model. |
| Resampling | 1,000 eye-level bootstrap resamples | 2,000 patient-level bootstrap resamples, with both eyes from the same patient re-tained together |
| Ensembles and MC dropout | Five-member ensemble and MC dropout planned | Not reported; instead, results were com-pared across independently trained models |
| Data for label-shift adaptation | Unlabeled intermediate visits | Unlabeled predictions from the follow-up visit; analyzed as a secondary, descriptive evaluation |
| Conformal prediction | Planned | Not reported in this manuscript; implemen-tation is available in the code repository |
| Additional outcomes | Not prespecified | Calibration intercept and slope, threshold-based performance measures, the class-conditional decomposition, the volume-level comparison of expected and observed IRF-positive B-scans, and the follow-up re-calibration analysis were added after the analysis plan was prepared |

## Notes

### Author Declarations

This study used only openly available, de-identified human data from the OLIVES dataset (https://doi.org/10.5281/zenodo.7105232), derived from the PRIME (NCT03531294) and TREX-DME (NCT01934556) clinical trials. Ethical approval and informed consent for the original trials are described in the OLIVES publication. Separate institutional review board approval and informed consent were not required for this secondary analysis.

## References

[1] JA Wells et al. Aflibercept, bevacizumab, or ranibizumab for diabetic macular edema: two-year results from a comparative effectiveness randomized clinical trial. Ophthalmology, 123:1351–1359, 2016.

[2] R Khoramnia et al. Exploring the role of retinal fluid as a biomarker for the management of diabetic macular oedema. Eye, 38:54–60, 2024.

[3] JP Ehlers et al. Retinal fluid volatility associated with interval tolerance and visual outcomes in diabetic macular edema in the VISTA Phase III trial. Am J Ophthalmol, 224:217–227, 2021.

[4] J De Fauw et al. Clinically applicable deep learning for diagnosis and referral in retinal disease. Nat Med, 24:1342–1350, 2018.

[5] H Bogunovic et al. RETOUCH: The retinal OCT fluid detection and segmentation benchmark and challenge. IEEE Trans Med Imaging, 38:1858–1874, 2019.

[6] DSW Ting et al. Artificial intelligence and deep learning in ophthalmology. Br J Ophthalmol, 103:167–175, 2019.

[7] U Schmidt-Erfurth et al. AI-based monitoring of retinal fluid in disease activity and under therapy. Prog Retin Eye Res, 86:100972, 2022.

[8] SG Finlayson et al. The clinician and dataset shift in artificial intelligence. N Engl J Med, 385:283–286, 2021.

[9] B Van Calster et al. Calibration: the Achilles heel of predictive analytics. BMC Med, 17:230, 2019.

[10] B Kompa, J Snoek, and AL Beam. Second opinion needed: communicating uncertainty in medical machine learning. NPJ Digit Med, 4:4, 2021.

[11] SE Davis, TA Lasko, G Chen, and ME Matheny. Calibration drift among regression and machine learning models for hospital mortality. In AMIA Annu Symp Proc, volume 2017, pages 625–634, 2017.

[12] G Kopanitsa. Validation is not enough: longitudinal evidence of post-deployment fragility in clinical AI systems. PLOS Digit Health, 5:e0001534, 2026.

[13] I Potapenko et al. Automated artificial intelligence-based system for clinical follow-up of patients with age-related macular degeneration. Acta Ophthalmol, 100:927–936, 2022.

[14] EB Mariottoni et al. Deep learning-assisted detection of glaucoma progression in spectral-domain OCT. Ophthalmol Glaucoma, 6:228–238, 2023.

[15] L Dai et al. A deep learning system for predicting time to progression of diabetic retinopathy. Nat Med, 30:584–594, 2024.

[16] M Prabhushankar et al. OLIVES dataset: ophthalmic labels for investigating visual eye semantics. In Adv Neural Inf Process Syst, volume 35, 2022. Datasets and Benchmarks Track.

[17] JF Payne et al. Randomized trial of treat and extend ranibizumab with and without navigated laser for diabetic macular edema: TREX-DME 1 year outcomes. Ophthalmology, 124:74–81, 2017.

[18] GS Collins et al. TRIPOD+AI statement: updated guidance for reporting clinical prediction models that use regression or machine learning methods. BMJ, 385:e078378, 2024.

[19] AS Tejani et al. Checklist for artificial intelligence in medical imaging (CLAIM): 2024 update. Radiol Artif Intell, 6:e240300, 2024.

[20] IE Tampu, A Eklund, and N Haj-Hosseini. Inflation of test accuracy due to data leakage in deep learning-based classification of OCT images. Sci Data, 9:580, 2022.

[21] K He, X Zhang, S Ren, and J Sun. Deep residual learning for image recognition. In Proc IEEE Conf Comput Vis Pattern Recognit, pages 770–778, 2016.

[22] C Guo, G Pleiss, Y Sun, and KQ Weinberger. On calibration of modern neural networks. In Proc Int Conf Mach Learn (PMLR), volume 70, pages 1321–1330, 2017.

[23] J Nixon et al. Measuring calibration in deep learning. In Proc IEEE/CVF Conf Comput Vis Pattern Recognit Workshops, 2019.

[24] A Kumar, P Liang, and T Ma. Verified uncertainty calibration. In Adv Neural Inf Process Syst, volume 32, 2019.

[25] Z Liu et al. A ConvNet for the 2020s. In Proc IEEE/CVF Conf Comput Vis Pattern Recognit, pages 11976–11986, 2022.

[26] M Saerens, P Latinne, and C Decaestecker. Adjusting the outputs of a classifier to new a priori probabilities: a simple procedure. Neural Comput, 14:21–41, 2002.

[27] ZC Lipton, YX Wang, and A Smola. Detecting and correcting for label shift with black box predictors. In Proc Int Conf Mach Learn (PMLR), volume 80, 2018.

[28] A Alexandari, A Kundaje, and A Shrikumar. Maximum likelihood with bias-corrected calibration is hard-to-beat at label shift adaptation. In Proc Int Conf Mach Learn (PMLR), volume 119, 2020.

[29] S Garg, Y Wu, S Balakrishnan, and ZC Lipton. A unified view of label shift estimation. In Adv Neural Inf Process Syst, volume 33, 2020.

